# Menopause is associated with systemic remodeling and greater overlap of disease-associated molecular signatures with older men

**DOI:** 10.64898/2026.12.09.26370089

**Authors:** Yifan Xiang, Sonny Vang, Muriel Babey, Pankaj Kapahi

## Abstract

Sex differences in age-related disease vary across the lifespan, yet whether reproductive aging alters their molecular relationships remains unclear. We integrated disease epidemiology with proteomic, metabolomic and longitudinal physiological data from UK Biobank to investigate menopause-associated systemic remodeling and disease-related molecular signatures. In age-matched groups, postmenopausal women exhibited higher incidence of osteoporosis, cerebral infarction and heart failure than premenopausal women. Across several diseases, disease-associated proteomic signatures showed greater overlap between postmenopausal women and older men than between premenopausal women or younger men. For type 2 diabetes, Jaccard similarity increased from 38.1% to 66.2%, with similar patterns for cardiovascular, inflammatory and respiratory diseases, but not osteoporosis. Longitudinal analyses identified changes in 77 circulating proteins and 202 of 251 measured metabolites across menopause, implicating immune, extracellular matrix and lipid-related pathways, alongside changes in adiposity, vascular physiology and bone mineral density. Despite this extensive remodeling, circulating molecular profiles provided only modest predictive information about menopausal timing, suggesting that circulating profiles may better reflect the systemic consequences of ovarian decline than the intrinsic mechanisms determining reproductive lifespan. Together these findings challenge the view that sex differences in age-related disease are fixed, suggesting instead that they are dynamically shaped by reproductive status and may be partly maintained by ovarian signaling during reproductive life.

## Introduction

Sex differences shape the incidence, progression and clinical manifestations of numerous age-related diseases^1,2^. Yet whether the molecular relationships underlying these differences remain stable throughout life or vary with reproductive aging is poorly understood^3,4^. Menopause offers a unique opportunity to investigate this question. Characterized by the loss of ovarian follicular activity and profound changes in endocrine signaling^5^, menopause is accompanied by widespread alterations in metabolic^6^, cardiovascular^7^, skeletal^8^, immune^9^ and neurological^10^ function. These changes raise a fundamental question: does reproductive aging reshape the molecular architecture of sex differences in aging and disease?

Ovarian hormones regulate metabolic homeostasis^11^, immune function^12^, vascular biology^13^ and tissue remodeling^14^, contributing to sex-specific physiological states throughout reproductive life. Their decline during menopause may therefore alter the molecular context in which age-related diseases develop. Although changes in systemic physiology across menopause are well documented^15^, whether the molecular signatures associated with these diseases also differ across reproductive aging remains largely unexplored. Do disease-associated molecular signatures become more similar between women and men across reproductive and chronological aging, or do distinct sex-specific relationships persist? Are these patterns conserved across diseases, or does reproductive aging reshape the molecular landscape of each disease differently? Resolving these questions could fundamentally change how we understand the relationship between sex, reproductive aging and disease susceptibility across the lifespan.

Understanding these relationships also requires defining how menopause intersects with systemic molecular aging. Circulating proteins and metabolites provide complementary readouts of endocrine, immune, metabolic and tissue-remodeling processes. Although previous studies have described menopause-associated molecular changes^16–18^, how longitudinal proteomic and metabolomic remodeling relates to concurrent changes in metabolic, cardiovascular and skeletal physiology remains incompletely understood. Which molecular pathways are altered across the menopausal transition, and how do these changes relate to broader physiological remodeling? An equally important question concerns the timing of reproductive aging. Age at menopause varies substantially among women, reflecting genetic, reproductive and environmental influences^19^. Yet it remains unclear whether circulating molecular profiles capture this variation or whether the molecular determinants and correlates of reproductive lifespan are distinct from the systemic changes accompanying menopause. Distinguishing these dimensions is essential for understanding how ovarian aging relates to broader systemic physiology.

Here, we integrated large-scale proteomic and metabolomic profiling with disease epidemiology and longitudinal molecular and physiological measurements in UK Biobank^20,21^ to investigate how reproductive aging intersects with systemic aging and sex differences in disease. Across several age-related diseases, we identified greater cross-sex similarity of disease-associated molecular signatures between postmenopausal women and older men than between premenopausal women and younger men, alongside substantial disease-specific heterogeneity. Longitudinal analyses revealed extensive remodeling of circulating immune-associated, extracellular matrix and lipid-related pathways across menopause, accompanied by changes in metabolic, vascular and skeletal physiology. Despite these widespread molecular changes, circulating profiles provided only modest predictive information about menopausal timing. Together, these findings suggest that the molecular relationships underlying sex differences in age-related disease vary across reproductive and chronological aging, challenging the view of sex differences in disease as static features of adult biology and highlighting menopause as an important context for understanding the intersection of reproductive and systemic aging.

## Results

### Age-related disease occurrence differs by menopausal status

We first asked whether menopausal status was associated with differences in age-related disease incidence, even among women of similar chronological age. Using UK Biobank data, we examined age-specific disease incidence among premenopausal women, postmenopausal women and men (Fig. 1). Striking differences emerged within the narrow overlapping age range of 49– 51 years. Compared with premenopausal women, postmenopausal women exhibited approximately fourfold higher incidence of osteoporosis (0.24% versus 0.06%), threefold higher incidence of cerebral infarction (0.012% versus 0.004%) and sixfold higher incidence of heart failure (0.013% versus 0.002%). More modest differences were observed for type 2 diabetes (0.09% versus 0.05%) and chronic obstructive pulmonary disease (COPD; 0.07% versus 0.04%). Thus, menopausal status was associated with pronounced, disease-specific differences in incidence even within a narrow chronological age range. These observations raised a broader question: do the molecular signatures associated with age-related diseases also change across sex and reproductive aging?

**Figure 1.**
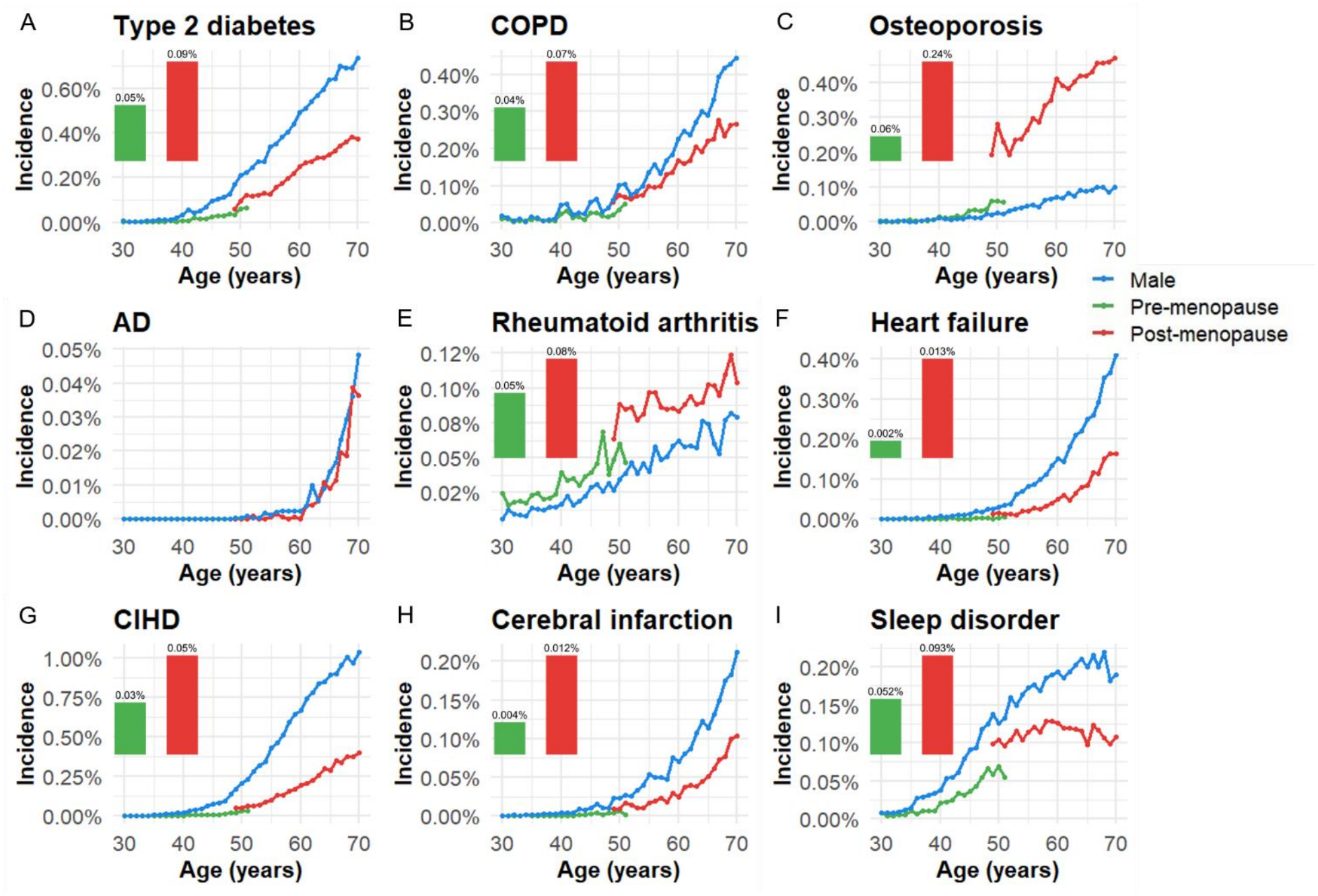
Age-specific incidence trajectories of major age-related diseases across menopausal status and sex. Age-specific annual incidence rates are shown for premenopausal women (green), postmenopausal women (red), and men (blue). For women, menopausal status was defined at each age according to age at menopause, with incident disease events classified as premenopausal when occurring before menopause and postmenopausal when occurring at or after menopause. Curves represent disease incidence at each year of age. **(A–I)** Age-specific incidence trajectories for type 2 diabetes **(A)**, chronic obstructive pulmonary disease (COPD) **(B)**, osteoporosis **(C)**, Alzheimer’s disease (AD) **(D)**, rheumatoid arthritis **(E)**, heart failure **(F)**, chronic ischemic heart disease (CIHD) **(G)**, cerebral infarction **(H)**, and sleep disorder **(I)**. Inset bar plots show mean incidence between ages 49 and 51 years among premenopausal and postmenopausal women, providing an age-restricted comparison of disease incidence by menopausal status.

### Disease-specific molecular signatures reveal shared and distinct relationships across sex and reproductive aging

To investigate this, we compared disease-associated proteins among premenopausal women, postmenopausal women and men without age stratification of the male population (Fig. 2; Supplementary Figures S1, S2, S3).

**Figure 2.**
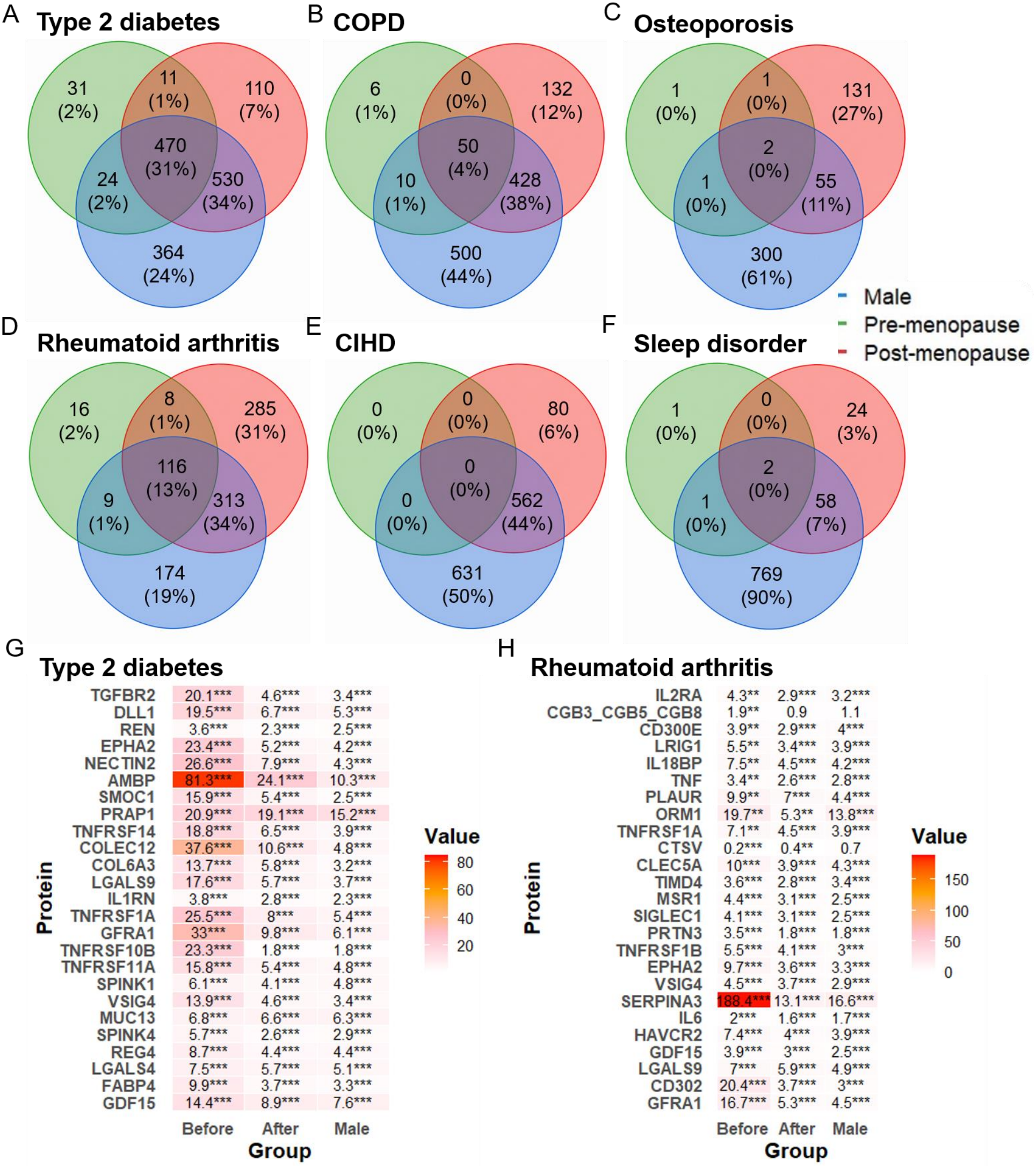
Disease-associated proteomic signatures differ across menopausal status and sex. Disease-associated circulating proteins were identified separately in premenopausal women (green), postmenopausal women (red), and men (blue) using age-adjusted logistic regression. **(A–F)** Venn diagrams showing overlap of significant disease-associated proteins among the three groups for type 2 diabetes **(A)**, chronic obstructive pulmonary disease (COPD) **(B)**, osteoporosis **(C)**, rheumatoid arthritis **(D)**, chronic ischemic heart disease (CIHD) **(E)**, and sleep disorder **(F)**. Numbers indicate the number of significant proteins within each intersection, and percentages indicate the proportion of the total set of significant proteins identified for each disease. **(G, H)** Heatmaps showing disease-association odds ratios (ORs) for selected proteins associated with type 2 diabetes **(G)** and rheumatoid arthritis **(H)** across premenopausal women (Pre-W), postmenopausal women (Post-W), and men. Proteins were prioritized according to statistical significance in premenopausal women after false discovery rate (FDR) correction. Values indicate ORs, and color intensity represents OR magnitude. Asterisks denote nominal statistical significance (P < 0.05 (*), P < 0.01 (**), P < 0.001 (***).

The extent of molecular overlap differed markedly across diseases. Type 2 diabetes exhibited extensive sharing, with 470 disease-associated proteins common to all three groups, alongside 110 proteins associated with disease only in postmenopausal women and 364 only in men. Rheumatoid arthritis also exhibited a substantial shared signature, with 116 proteins associated with disease across all three groups. In sharp contrast, osteoporosis showed remarkably limited overlap, with only two proteins shared across all groups and 300 proteins uniquely associated with disease in men. These findings highlight substantial disease-specific heterogeneity in the overlap of proteomic associations across sex and menopausal status.

We next examined whether shared disease-associated proteins exhibited similar directions and magnitudes across groups (Fig. 2G,H). In type 2 diabetes, proteins involved in inflammatory signaling, growth-factor pathways and extracellular matrix regulation, including TGFBR2, DLL1, EPHA2, TNFRSF14, TNFRSF11A and GDF15, showed prominent associations in premenopausal women. Many of these associations persisted in postmenopausal women and men, although their effect sizes were generally attenuated. Rheumatoid arthritis similarly exhibited shared associations involving inflammatory and immune-regulatory proteins, including TNF, TNFRSF1A, TNFRSF1B, IL6, IL18BP, HAVCR2 and SERPINA3, with SERPINA3 associated with disease across all three groups.

We further asked whether these patterns extended beyond the proteome. Complementary metabolomic analyses revealed greater overlap of disease-associated metabolites between postmenopausal women and men than between premenopausal women and men across multiple diseases (Supplementary Figure S4). Together, these findings reveal greater cross-sex overlap of disease-associated proteomic signatures in older groups across several diseases, alongside persistent disease-specific heterogeneity, particularly for osteoporosis.

### Disease-associated proteomic signatures show greater cross-sex similarity in older groups

We further explored if disease associated molecular signatures differ across sex, menopausal status and chronological age to distinguish changes resulting from aging. Using UK Biobank plasma proteomic data, we identified proteins associated with age-related diseases in premenopausal women (Pre-W), postmenopausal women (Post-W), younger men (Young-M) and older men (Old-M), with men stratified at age 50. We quantified cross-sex molecular similarity by comparing shared disease-associated proteins and calculating Jaccard similarity indices between Pre-W and Young-M and between Post-W and Old-M (Fig. 3).

**Figure 3.**
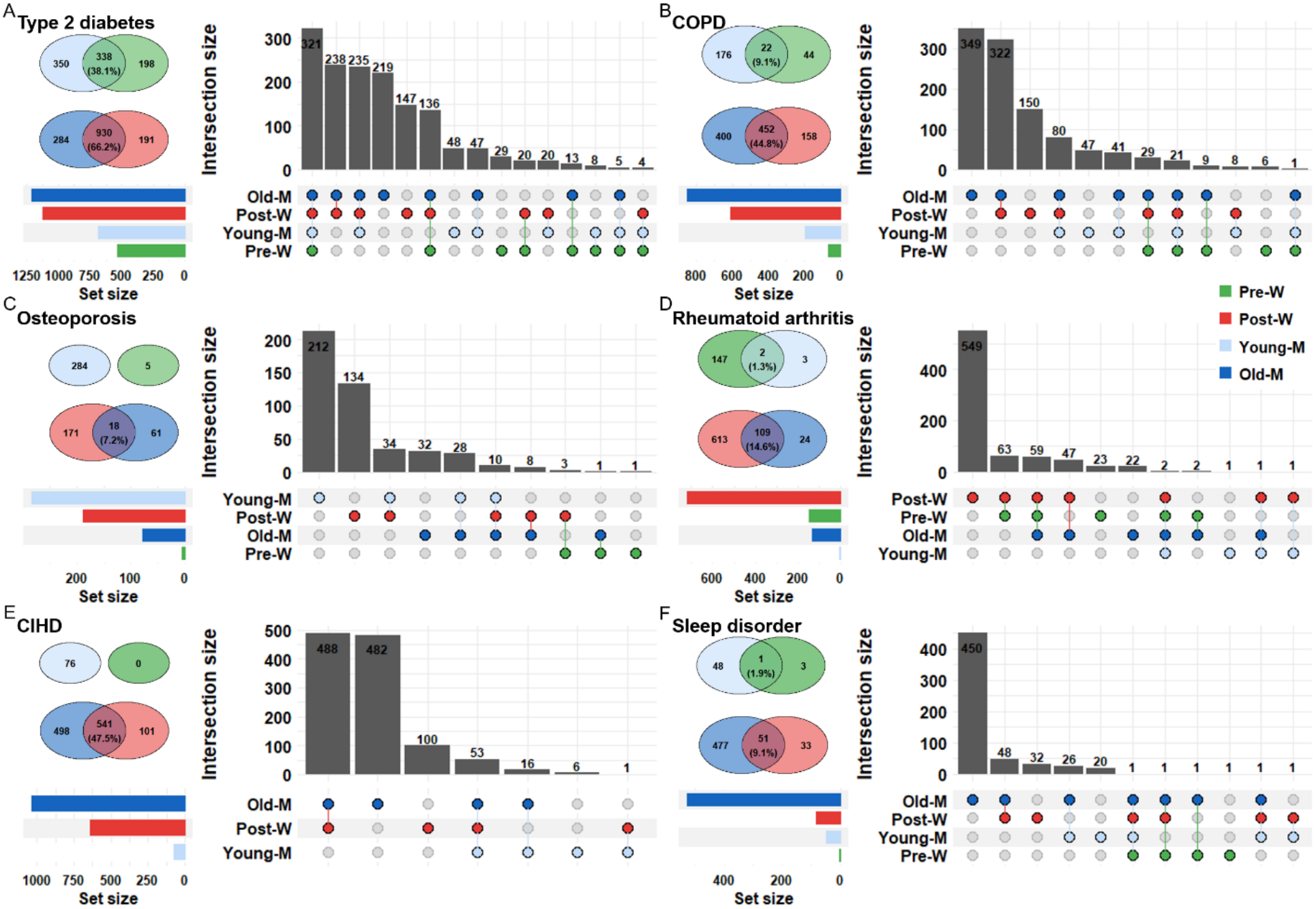
Disease-associated proteomic architecture shows greater convergence between postmenopausal women and older men. (A–F) Comparison of significant disease-associated proteins across premenopausal women (Pre-W, green), postmenopausal women (Post-W, red), younger men aged ≤50 years (Young-M, light blue), and older men aged >50 years (Old-M, dark blue) for type 2 diabetes **(A)**, chronic obstructive pulmonary disease (COPD) **(B)**, osteoporosis **(C)**, rheumatoid arthritis **(D)**, chronic ischemic heart disease (CIHD) **(E)**, and sleep disorder **(F)**. Disease-associated proteins were identified separately within each group using age-adjusted logistic regression, with significance defined as Benjamini–Hochberg false discovery rate (FDR) < 0.05. UpSet plots show proteins unique to or shared among combinations of the four groups. Horizontal bars indicate the total number of significant disease-associated proteins identified within each group, and vertical bars indicate the number of proteins within each intersection. Insets show pairwise overlap between Pre-W and Young-M and between Post-W and Old-M. Numbers indicate proteins unique to each group or shared between groups, and percentages within the intersections represent the Jaccard index, calculated as the number of shared proteins divided by the total number of unique proteins identified across the two groups. Across most diseases examined, disease-associated proteomic signatures showed substantially greater similarity between Post-W and Old-M than between Pre-W and Young-M, supporting increased convergence of disease-associated molecular architecture in the postmenopausal and older-age context. Osteoporosis represented a notable exception, highlighting persistent disease-specific heterogeneity.

A striking pattern emerged across several diseases: disease-associated proteomic signatures showed substantially greater cross-sex similarity between postmenopausal women and older men than between premenopausal women and younger men. In type 2 diabetes, 338 proteins were shared between Pre-W and Young-M (Jaccard index, 38.1%), compared with 930 proteins between Post-W and Old-M (66.2%). Similar differences were observed for COPD, with Jaccard indices rising from 9.1% to 44.8%, and rheumatoid arthritis, from 1.3% to 14.6%. Sleep disorder exhibited a smaller but directionally consistent difference, from 1.9% to 9.1%.

The most pronounced contrast was observed for chronic ischemic heart disease (CIHD). At the applied significance threshold, no disease-associated proteins were shared between Pre-W and Young-M, whereas Post-W and Old-M shared 541 proteins, corresponding to a Jaccard index of 47.5%. However, this pattern was not universal. Osteoporosis showed no comparable increase in cross-sex similarity, revealing substantial heterogeneity across diseases.

To identify disease-associated molecular features shared across both sex and chronological age, we examined proteins associated with disease in all four groups: Pre-W, Post-W, Young-M and Old-M (Supplementary Figure S5). Type 2 diabetes exhibited the largest preserved signature, with 321 proteins associated with disease across all four groups, followed by COPD with 21 shared proteins. In contrast, osteoporosis, rheumatoid arthritis, CIHD and sleep disorder exhibited little or no four-way overlap, emphasizing the marked heterogeneity of disease-associated molecular signatures.

Among proteins shared across all four groups, the directions of association were generally concordant, but their magnitudes differed. In type 2 diabetes, many proteins exhibited stronger disease associations in premenopausal women, despite relatively similar mean circulating protein levels among disease cases across groups. Comparable patterns were observed for COPD (Supplementary Figure S5G–J).

Together, these findings reveal greater cross-sex overlap of disease-associated proteomic signatures in older groups across several diseases, alongside persistent disease-specific heterogeneity, particularly for osteoporosis.

### Longitudinal molecular profiling reveals extensive systemic remodeling across menopause

Having identified differences in disease-associated molecular signatures across sex and reproductive aging, we next asked how the circulating molecular landscape changes within women across the menopausal transition. We analyzed paired proteomic measurements obtained before and after menopause in 390 women, with mean ages of 51.0 years at baseline and 57.8 years at follow-up (Fig. 4A,B). Among 1,463 circulating proteins, 77 changed significantly after false discovery rate correction (FDR < 0.05), including 37 that increased and 40 that decreased (Fig. 4C and Supplementary Table S1).

**Figure 4.**
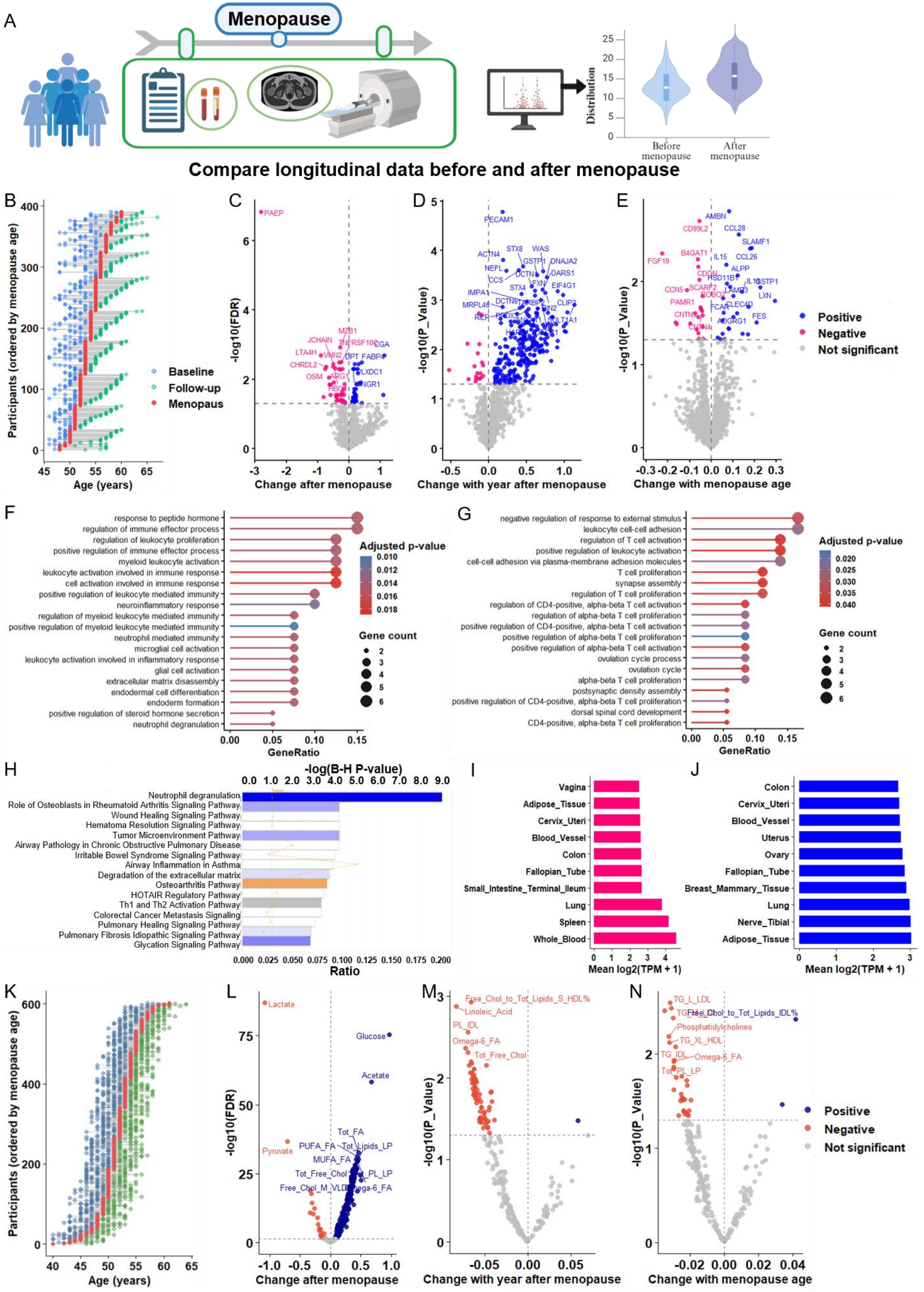
Longitudinal multi-omics remodeling across the menopausal transition. (A) Overview of the longitudinal study design. **(B)** Paired plasma proteomic measurements obtained before and after menopause in 390 women. Blue, green, and red points indicate baseline assessment, follow-up assessment, and age at menopause, respectively. **(C)** Volcano plot showing longitudinal changes in circulating proteins after versus before menopause. Positive values indicate proteins that increased after menopause, whereas negative values indicate proteins that decreased. Seventy-seven proteins remained significant after false discovery rate (FDR) correction. **(D)** Associations between longitudinal protein changes and years since menopause. Positive coefficients indicate greater increases, or smaller decreases, with longer time since menopause. **(E)** Associations between longitudinal protein changes and age at menopause. Positive coefficients indicate greater protein changes among women with later menopause. **(F,G)** Gene Ontology (GO) Biological Process enrichment analyses of proteins significantly decreased **(F)** or increased **(G)** after menopause. Dot size represents the number of proteins contributing to each enriched term, and color indicates the adjusted *P* value. **(H)** Ingenuity Pathway Analysis (IPA) of the 77 proteins significantly altered after FDR correction. Bars represent pathway enrichment (−log Benjamini–Hochberg-adjusted *P* value), and the overlaid line indicates the pathway ratio. **(I,J)** GTEx tissue-expression patterns of genes encoding proteins that decreased **(I)** or increased **(J)** after menopause. Bars represent mean tissue-expression scores calculated as mean log₂(TPM + 1). **(K)** Longitudinal metabolomic analysis of paired NMR-based measurements obtained before and after menopause in 601 women. **(L)** Volcano plot showing longitudinal changes in circulating metabolites after versus before menopause. Of 251 measured metabolites, 202 remained significantly altered after FDR correction. **(M)** Associations between longitudinal metabolite changes and years since menopause. Positive coefficients indicate greater increases, or smaller decreases, with longer time since menopause. **(N)** Associations between longitudinal metabolite changes and age at menopause. Positive coefficients indicate greater metabolite changes among women with later menopause.

Longitudinal changes in 266 proteins were associated with years since menopause, whereas changes in 48 proteins were associated with age at menopause (Fig. 4D,E). These findings reveal substantial within-individual proteomic remodeling across menopause, with molecular changes associated with both menopausal timing and the interval since menopause.

We next investigated which biological processes were most prominently represented among the changing proteins. Pathway enrichment analyses revealed contrasting patterns of immune-associated remodeling. Proteins that declined across menopause were enriched for innate immune processes, including myeloid leukocyte activation, neutrophil-mediated immunity and regulation of immune effector responses. In contrast, proteins that increased were enriched for processes associated with adaptive immunity, particularly T-cell activation, proliferation and leukocyte adhesion (Fig. 4F,G). Ingenuity Pathway Analysis identified neutrophil degranulation as the most significantly enriched canonical pathway(−log[BH P] = 8.78), with a negative predicted activation score (z = −3.36). This signature included ARG1, CD177, FCGR3B, CLEC4D, MMP8, MMP9 and RETN (Fig. 4H). Additional enriched pathways implicated extracellular matrix turnover, wound healing, osteoblast-related signaling and T-helper-cell activation. These findings reveal divergent remodeling of circulating innate and adaptive immune-associated signatures across menopause, alongside changes in extracellular matrix organization and skeletal regulatory pathways.

To investigate the tissue context of these changes, we mapped genes encoding menopause-associated proteins to tissue-expression profiles from the Genotype-Tissue Expression (GTEx) project^22^ (Fig. 4I,J). GTEx analyses provided tissue-expression context for genes encoding proteins that changed across menopause (Fig. 4I,J). Genes encoding proteins that decreased after menopause showed relatively high expression in whole blood, spleen, lung, terminal ileum, blood vessels, adipose tissue and female reproductive tissues. In contrast, genes encoding proteins that increased after menopause showed relatively high expression across adipose, neural, pulmonary, reproductive and vascular tissues. These patterns were consistent with the systemic nature of menopause-associated proteomic remodeling.

To further characterize tissue specificity, we examined genes exhibiting organ-enriched expression. Of the 77 genes encoding proteins that changed significantly across menopause, 22 (28.6%) met the stringent criterion for organ-specific expression, including 13 (59.1%) associated with immune-related tissues. These included genes involved in neutrophil function and extracellular matrix remodeling (MMP8, MMP9, CD177, FCGR3B and RETN), consistent with the immune and matrix-remodeling pathways identified through GO and IPA analyses. Additional tissue-specific genes mapped to the brain (MDGA1 and NPTX1), pituitary (CGA and GAL), female reproductive tissues (PAEP and WFIKKN2) and adipose tissue (FABP4). Together, these findings reveal a prominent immune-related tissue-expression signature within the menopause-associated proteome, accompanied by tissue-specific signals spanning neuroendocrine, reproductive and metabolic systems.

We then asked whether this remodeling extended beyond the proteome. Among 601 women with paired metabolomic measurements, 202 of 251 measured metabolites changed significantly across menopause after FDR correction (Fig. 4K–N). These changes were dominated by lipoprotein subclasses, cholesterol fractions, triglycerides and fatty acids, revealing extensive alterations in circulating lipid-related molecular profiles. Changes in 76 metabolites were associated with years since menopause, whereas changes in 32 were associated with age at menopause. Given the lipid-enriched composition of the NMR platform, these findings primarily characterize remodeling of lipid and lipoprotein metabolism rather than the broader metabolome.

Together, these longitudinal analyses reveal extensive within-individual remodeling of circulating molecular signatures across menopause, encompassing immune-associated, extracellular matrix and lipid-related pathways. These findings establish a longitudinal molecular context for understanding how reproductive aging intersects with systemic physiology and the disease-associated molecular signatures observed across sex and age groups.

### Menopause-associated molecular remodeling parallels changes in systemic physiology

To determine whether molecular remodeling across menopause was accompanied by changes in systemic physiology, we examined longitudinal metabolic, vascular and skeletal phenotypes across the menopausal transition (Supplementary Figure S6). Women exhibited increases in BMI, subcutaneous and visceral adipose tissue volumes, and liver fat fraction. Notably, visceral adipose tissue volume increased by 16.8% and liver fat fraction increased by 24.3%, indicating changes in both adiposity and ectopic fat accumulation. In parallel, vascular measures increased, including central systolic blood pressure (5.5mmHg), whereas bone mineral density declined at both the lumbar spine (6.7%) and femoral neck (5.2%). Thus, the molecular remodeling accompanying menopause occurred alongside physiological changes spanning adiposity, vascular physiology and the skeleton.

We next examined whether these physiological changes varied with menopausal timing and time since menopause. Later age at menopause was associated with smaller longitudinal increases in BMI, central pulse pressure and central systolic blood pressure, whereas time since menopause was associated with changes in lumbar spine and femoral neck bone mineral density. These findings suggest that menopausal timing and the interval since the transition relate to different aspects of systemic physiological remodeling.

### Circulating molecular profiles reveal widespread associations but limited prediction of menopausal timing

The extensive molecular remodeling observed across menopause raised a distinct question: does the circulating molecular landscape also capture when menopause occurs? To investigate whether systemic molecular profiles reflect inter-individual variation in menopausal timing, we analyzed 2,904 circulating proteins in 7,328 women with available menopause information using machine-learning approaches to predict age at menopause (Fig. 5; Supplementary Table S2). Despite the broad molecular changes accompanying the transition, predictive performance was modest. Elastic Net achieved an R² of 0.092 in the held-out test set and a mean R² of 0.084 ± 0.015 across 50 repeated train–test splits, retaining 220 predictors with non-zero coefficients. Thus, circulating proteomic profiles captured only a small proportion of the variation in menopausal timing.

**Figure 5.**
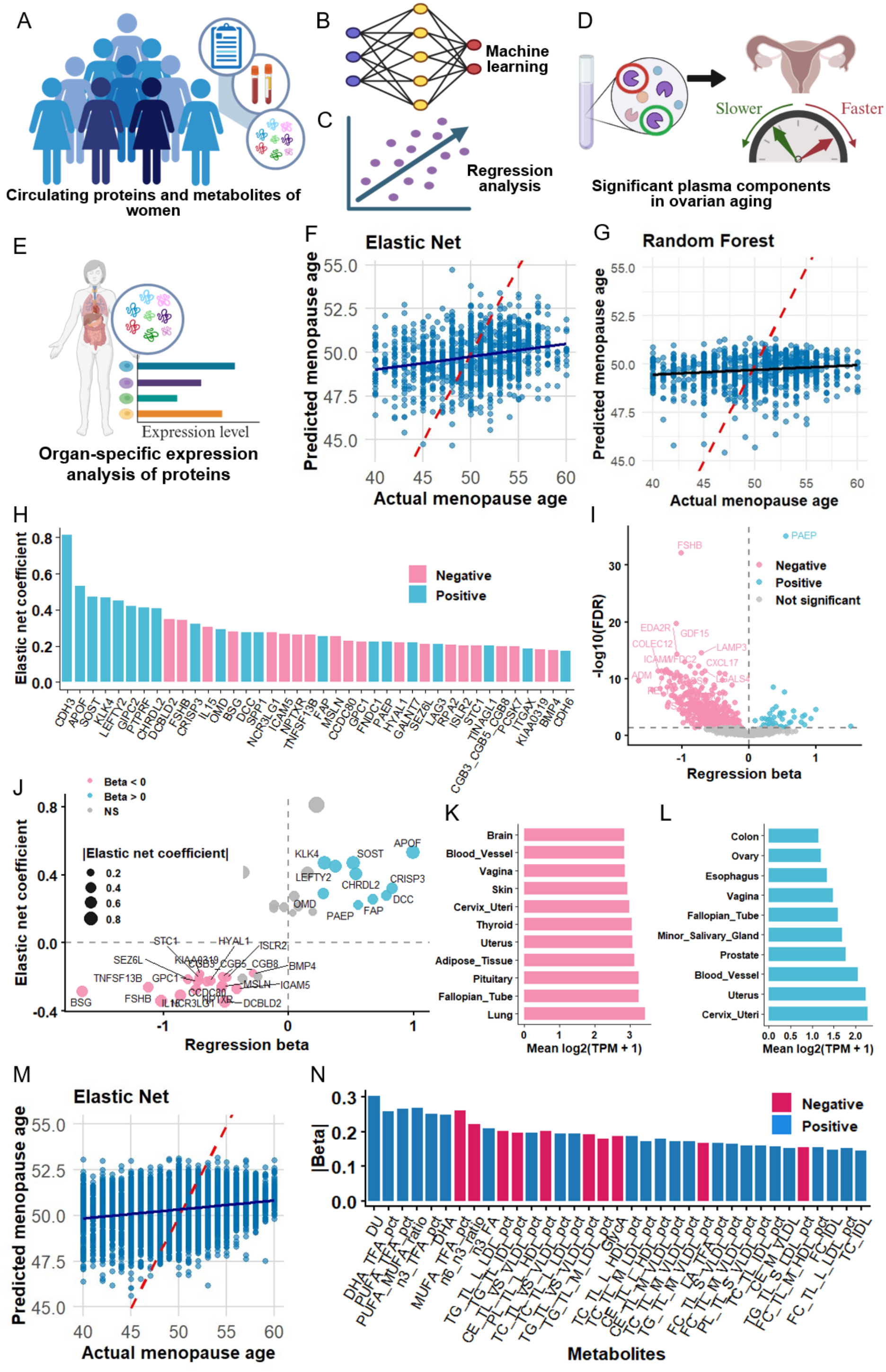
Multi-omics prediction of menopausal age identifies molecular signatures associated with menopausal timing and their tissue-expression patterns. (A–E) Overview of the analytical framework. **(A)** Study population and collection of phenotypic and circulating molecular data. **(B–D)** Machine-learning and regression-based approaches used to identify molecular features associated with menopausal age. **(E)** GTEx tissue-expression mapping of genes encoding menopause-associated circulating proteins. **(F,G)** Prediction of menopausal age from circulating proteomic profiles. **(F)** Elastic Net prediction of menopausal age. Across repeated train–test splits, the model achieved a mean R² of 0.084 ± 0.015, root mean squared error (RMSE) of 4.93 ± 0.10 years, and mean absolute error (MAE) of 3.73 ± 0.05 years. **(G)** Random Forest prediction of menopausal age (mean R² = 0.037 ± 0.008, RMSE = 5.07 ± 0.10 years, and MAE = 3.82 ± 0.05 years). Each point represents one participant in the held-out test set. Solid lines indicate the fitted relationship between observed and predicted menopausal age, and dashed lines indicate the line of identity (*y* = *x*). Elastic Net showed the strongest performance among the evaluated proteomic models and was used to prioritize protein predictors for subsequent analyses. **(H)** Top 40 proteins retained by the Elastic Net model, ranked by the absolute magnitude of their coefficients. Bars indicate proteins positively or negatively associated with menopausal age. **(I)** Volcano plot showing associations between individual circulating proteins and menopausal age in regression analyses adjusted for age and body mass index. Significant associations after false discovery rate (FDR) correction are highlighted. **(J)** Comparison of Elastic Net coefficients and regression effect estimates. Twenty-eight proteins were identified by both approaches and showed concordant directions of association, defining a high-confidence molecular signature associated with menopausal timing. Point size represents the absolute magnitude of the Elastic Net coefficient. **(K,L)** GTEx tissue-expression patterns of genes encoding the 28 proteins identified by both Elastic Net and regression analyses. **(K)** Proteins negatively associated with menopausal age, corresponding to higher circulating levels among women with earlier menopause. **(L)** Proteins positively associated with menopausal age, corresponding to higher circulating levels among women with later menopause. Bars represent mean tissue-expression scores calculated as mean log₂(TPM + 1). **(M)** Elastic Net prediction of menopausal age from circulating metabolomic profiles. Across repeated train–test splits, the model achieved a mean R² of 0.043 ± 0.003, RMSE of 4.42 ± 0.03 years, and MAE of 3.31 ± 0.02 years. **(N)** Top 35 metabolites significantly associated with menopausal age in regression analyses, ranked by FDR-adjusted *P* value. Bars indicate positive or negative associations with menopausal age.

This limited predictive performance contrasted with widespread individual molecular associations. Regression analyses identified 591 proteins associated with age at menopause after false discovery rate correction, of which 28 were also retained by Elastic Net with concordant directions of association (Fig. 5I,J; Supplementary Table S3). Of these, 18 were negatively associated with age at menopause, including FSHB, IL15, TNFSF13B and BMP4, whereas 10 showed positive associations, including PAEP, APOF, SOST and CHRDL2. FSHB exhibited a prominent negative association, consistent with the relationship between gonadotropin signaling and reproductive aging, whereas APOF, a protein involved in lipid transport, showed a strong positive association. Additional proteins were involved in immune regulation (IL15, TNFSF13B), skeletal remodeling (SOST) and BMP signaling (BMP4, CHRDL2), highlighting the biological diversity of circulating molecular correlates of menopausal timing.

To further characterize the tissue context of these associations, we examined GTEx expression profiles of genes encoding the 28 concordant proteins (Fig. 5K,L). Nine genes (32.1%) met the criterion for organ-specific expression, including FSHB in the pituitary, NPTXR and SEZ6L in the brain, and PAEP and LEFTY2 in female reproductive tissues. Additional genes showed specificity for vascular (SOST), hepatic (APOF) and salivary gland (CRISP3) tissues. These findings reveal diverse tissue-expression patterns among proteins associated with menopausal timing, despite their limited collective predictive information.

We next asked whether metabolomic profiles provided complementary insight into menopausal timing. Among 62,608 women (Supplementary Table S4), 209 of 251 measured metabolites were associated with age at menopause after multiple-testing correction, predominantly involving fatty acids and lipoprotein-related traits (Fig. 5M,N; Supplementary Table S5). Nevertheless, predictive performance remained modest across models (R² = 0.043–0.081). Thus, widespread metabolomic associations, like their proteomic counterparts, translated into limited prediction of age at menopause.

To investigate whether genetic evidence supported selected molecular associations with menopausal timing and status, we performed Mendelian randomization (MR) analyses integrating genetically predicted circulating protein levels with menopause-related outcomes (Fig. 6A; Supplementary Tables S6 and S7). For age at menopause, comparison of MR results with observational regression analyses identified 34 overlapping proteins, of which 14 showed concordant directions of association. Twelve proteins, including TFPI, DSC2, COL9A1, PAM, SLITRK1, NECTIN4, ACVRL1, AGR2, XG, MSMB, IGFBP2 and VGF, showed negative associations in both analyses, linking higher circulating protein levels with earlier menopause. In contrast, IL5RA and PON1 showed positive associations with later menopause (Fig. 6B). Among these proteins, TFPI exhibited the strongest MR evidence (β = −0.143, P = 1.65 × 10⁻⁴), identifying it as a candidate molecular correlate of menopausal timing supported by both observational and genetic analyses.

**Figure 6.**
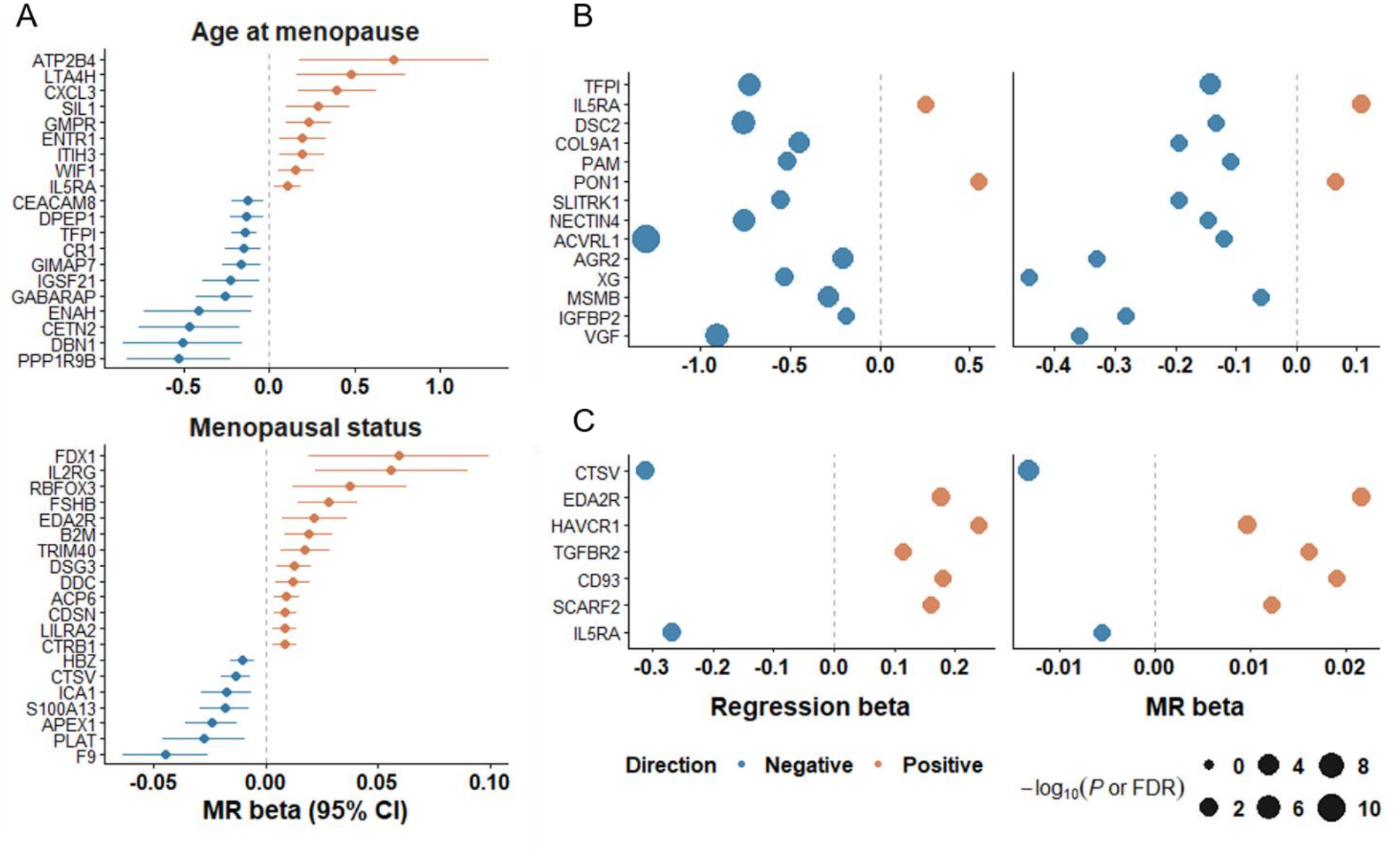
Mendelian randomization reveals directionally concordant protein associations with observational analyses of menopause-related traits. **(A)** Representative protein associations with age at menopause and menopausal status identified by Mendelian randomization (MR). The 20 proteins with the smallest nominal MR P values for each outcome are shown. Points represent MR effect estimates (β), and horizontal lines indicate 95% confidence intervals. **(B)** Fourteen proteins showing directionally concordant associations with age at menopause in observational regression and MR analyses. Effect estimates (β) from observational regression and MR analyses are displayed separately. **(C)** Seven proteins showing directionally concordant associations between longitudinal changes across the menopausal transition and MR analyses of menopausal status. Effect estimates (β) from longitudinal regression and MR analyses are displayed separately. In panels B and C, dot size represents statistical significance, expressed as −log₁₀(P value) for MR analyses and −log₁₀(FDR-adjusted P value) for observational analyses. Dot color indicates the direction of association (positive or negative). Dashed vertical lines indicate β = 0. All displayed MR associations were nominally significant (P < 0.05).

We next examined whether MR findings were concordant with longitudinal changes in circulating proteins across the menopausal transition. Ten proteins were identified in both the longitudinal and MR analyses of menopausal status, seven of which showed concordant directions of association. CTSV and IL5RA decreased after menopause and showed negative MR associations with menopausal status, whereas EDA2R, CD93, HAVCR1, SCARF2 and TGFBR2 increased after menopause and showed positive MR associations (Fig. 6C). Notably, CTSV exhibited a significant longitudinal decrease (FDR = 0.005) together with an inverse MR association (β = −0.0132, P = 6.97 × 10⁻⁵), providing particularly strong evidence of concordance across analytical approaches.

Together, these findings identify a subset of circulating proteins with concordant associations across observational, longitudinal and genetic analyses, highlighting candidate molecular pathways linked to menopausal timing and status. Although these complementary approaches strengthen the evidence for selected molecular associations, further investigation is needed to establish their causal roles in reproductive aging.

Collectively, these analyses reveal that extensive molecular remodeling across menopause and widespread associations with menopausal timing do not translate into strong prediction of age at menopause. These findings suggest that circulating molecular profiles capture multiple aspects of reproductive aging, while providing limited information about the timing of the menopausal transition.

## Discussion

Sex differences in age-related disease are often considered defining features of male and female biology^1^, yet their molecular relationships may change across the lifespan^4^. Here, we show that disease-associated molecular signatures exhibit greater cross-sex similarity between postmenopausal women and older men than between premenopausal women and younger men across several age-related diseases, while retaining substantial disease-specific heterogeneity. Longitudinal analyses further revealed extensive remodeling of circulating immune-associated, extracellular matrix and lipid-related pathways across menopause, accompanied by changes in metabolic, vascular and skeletal physiology. Strikingly, despite these widespread molecular alterations, circulating profiles captured only a modest proportion of the variation in menopausal timing. Together, these findings suggest that the molecular architecture of sex differences in age-related disease is dynamic across reproductive and chronological aging, positioning menopause as an important biological context for understanding the intersection of reproductive aging, systemic physiology and disease.

A central finding is that sex-specific differences can be dynamic with markedly greater overlap of disease-associated molecular signatures between postmenopausal women and older men. This pattern was particularly pronounced for type 2 diabetes, chronic obstructive pulmonary disease and chronic ischemic heart disease, raising the possibility that sex-specific molecular relationships associated with disease change across the lifespan. Previous work has demonstrated that sex differences in circulating cardiovascular biomarkers vary by menopausal and hormonal status^23^. During reproductive life, ovarian endocrine activity contributes to sex-specific metabolic, immune, vascular and tissue-remodeling states^11–13^. The decline in ovarian hormone signaling during menopause could therefore alter the physiological context in which age-related diseases develop.

Importantly, greater cross-sex similarity did not represent a uniform shift toward a male molecular state. The extent of overlap varied substantially across diseases, with osteoporosis exhibiting a distinct pattern despite the pronounced similarities observed for several cardiometabolic and inflammatory conditions. Moreover, even proteins associated with disease across all four sex- and age-related groups differed in their association strengths, despite generally concordant directions of association and relatively similar circulating concentrations among disease cases. Previous population-scale analyses have demonstrated sex differences in circulating protein abundance and genetic regulation^24^. Thus, shared disease-associated molecular signatures do not necessarily imply equivalent molecular relationships or biological mechanisms. These findings suggest that sex differences in disease reflect a combination of conserved molecular features and disease-specific associations that vary across reproductive and chronological aging. Rather than a uniform convergence of female and male molecular states, our results reveal a heterogeneous organization of disease-associated molecular relationships across sex, menopausal status and age.

These findings can be interpreted within the framework of the Reproductive Resilience Hypothesis (RRH), which proposes that reproductive demands can favor physiological programs that sustain somatic maintenance and survival^4^. Rather than viewing reproduction and longevity solely as competing investments, RRH suggests that reproductive function may actively contribute to organismal resilience. The ovary, through its endocrine and inter-organ signaling activities, may help maintain sex-specific metabolic, immune and tissue-remodeling states during reproductive life. Menopause may therefore represent more than the cessation of fertility: it may mark a transition during which the attenuation of ovarian signaling weakens reproductive–somatic coupling and contributes to increased vulnerability to age-related disease^25,26^. Although the contributions of menopause and chronological aging cannot be fully disentangled, these observations suggest that the loss of reproductive–somatic coupling may be an important organizing principle of female aging.

What systemic molecular changes accompany this reproductive transition? By examining paired proteomic and metabolomic measurements obtained before and after menopause, we identified extensive within-individual remodeling that extends beyond differences observed in cross-sectional comparisons. Particularly notable were contrasting changes in immune-associated signatures: proteins declining across menopause were enriched for innate immune processes, including myeloid leukocyte activation and neutrophil-mediated immunity, whereas increasing proteins were enriched for T-cell activation and proliferation. Pathway analyses further implicated neutrophil degranulation and T-helper-cell signaling.

These findings extend previous observations of changes in immune cell populations, inflammatory mediators and lymphocyte function after menopause^27^. Rather than indicating a generalized increase or suppression of immune activity, our results suggest that menopause is accompanied by a shift in the relative representation of circulating innate and adaptive immune-associated programs. Such remodeling is biologically plausible given the regulatory effects of ovarian hormones on immune function^12^, although the cellular origins and functional consequences of these changes remain to be established.

The systemic nature of menopause-associated remodeling was further evident in pathways involving extracellular matrix turnover, tissue repair, skeletal regulation and lipid metabolism. Proteomic analyses identified changes involving matrix metalloproteinases and osteoblast-related signaling, while metabolomic profiling revealed extensive alterations in circulating lipid- and lipoprotein-related traits, consistent with previous longitudinal evidence of menopause-associated metabolic remodeling^18^. These molecular changes occurred alongside increases in adiposity and vascular measures and declines in lumbar spine and femoral neck bone mineral density, consistent with established physiological changes accompanying menopause^28–30^.

Moreover, age at menopause and time since menopause were associated with different aspects of longitudinal physiological change, suggesting that reproductive timing and menopausal duration may capture distinct dimensions of systemic remodeling. Consistent with the breadth of these findings, an independent proteomic study of spontaneous menopause identified coordinated changes across inflammatory, metabolic, and neuronal processes that tracked more closely with hormonal status than with age^31^. By integrating longitudinal molecular and physiological measurements, our study links menopause-associated molecular remodeling with concurrent changes in metabolic, cardiovascular, and skeletal physiology, providing a more comprehensive view of the systemic changes accompanying the menopausal transition.

An unexpected finding was the contrast between extensive systemic molecular remodeling across menopause and the limited ability of circulating molecular profiles to predict its timing. Although hundreds of circulating proteins and metabolites were associated with age at menopause, their combined predictive performance was modest. The proteins identified through complementary predictive and regression analyses encompassed reproductive endocrine, immune, metabolic, extracellular matrix and skeletal pathways, suggesting that menopausal timing is associated with diverse aspects of systemic physiology. However, circulating molecular associations did not translate into strong prediction of reproductive lifespan. This contrasts with the substantial genetic contribution to menopausal timing established by large-scale genome-wide association studies^19,32^ and with the ability of circulating molecular profiles to capture aspects of chronological and biological aging^33^. One interpretation is that the processes determining reproductive lifespan are not fully represented by circulating molecular measurements, particularly when these are obtained at limited time points. Intrinsic ovarian processes, including follicular depletion and local tissue remodeling, may be incompletely reflected in the systemic circulation^34^. Supporting the dynamic nature of ovarian aging beyond reproductive cessation, recent proteomic profiling of human postmenopausal ovaries revealed continued molecular remodeling across subsequent decades, involving extracellular matrix organization, inflammatory signaling and complement-associated pathways^35^. Although the relationship between these ovarian changes and circulating molecular signatures remains unclear, these findings highlight the complexity of tissue-specific aging processes that may not be fully captured by systemic measurements. Thus, the molecular correlates of menopausal timing and the systemic changes accompanying menopause appear to represent related but distinguishable dimensions of reproductive aging.

Several limitations warrant consideration. The analyses were conducted primarily in UK Biobank participants, potentially limiting generalizability, while self-reported menopausal status and age at menopause may introduce misclassification. Although longitudinal measurements enabled characterization of within-individual molecular and physiological changes, they cannot fully distinguish menopause-associated remodeling from chronological aging or other time-dependent influences. Similarly, the observational design does not establish that menopause drives the greater cross-sex similarity of disease-associated molecular signatures observed in older groups. Molecular overlap was defined using statistical significance thresholds and may therefore be influenced by differences in sample size, disease prevalence and statistical power across groups. Greater overlap should not be interpreted as convergence in circulating protein abundance, biological function or disease mechanisms. Differences in molecular coverage also limit comparisons between proteomic and metabolomic findings, particularly because the NMR-based platform predominantly measured lipid- and lipoprotein-related traits. Furthermore, circulating molecular profiles and GTEx tissue-expression analyses cannot establish the cellular origins or functional consequences of the observed changes. Although Mendelian randomization provided complementary genetic evidence for selected associations, these analyses remain subject to instrumental-variable assumptions. Finally, molecular measurements obtained at limited time points may incompletely capture the dynamic ovarian processes governing reproductive lifespan. Future studies incorporating age-matched longitudinal comparisons, repeated reproductive hormone measurements, ovarian reserve markers, longitudinal disease outcomes and functional investigations will be important for disentangling the contributions of reproductive and chronological aging.

Together, our findings challenge the view that sex differences in the molecular signatures of age-related disease are fixed features of adult biology. Greater cross-sex overlap in several diseases, alongside persistent disease-specific differences, reveals a heterogeneous organization of disease-associated molecular relationships across reproductive and chronological aging. These observations, together with extensive systemic remodeling across menopause and limited molecular prediction of menopausal timing, highlight reproductive status as a fundamental dimension of aging biology that warrants consideration alongside chronological age.

## Methods

### Data sources and processing

All population-based analyses were conducted using data from the UK Biobank^20,21^. Plasma metabolomic measurements were obtained from the UK Biobank NMR metabolomics dataset, which provides quantitative measurements of circulating lipids, lipoproteins and other metabolic biomarkers. Participants were included according to the availability of phenotypic, proteomic, metabolomic and clinical data required for each analysis, following the relevant quality-control procedures. For analyses predicting age at menopause, clinical characteristics and circulating molecular measurements were included as candidate predictors. Variables with more than 20% missing values were excluded, whereas variables with 20% or less missingness were imputed using the median. Continuous molecular measurements were processed according to the requirements of the respective analyses.

For Mendelian randomization (MR) analyses, summary-level genetic association data for circulating plasma proteins were obtained from the UK Biobank Pharma Proteomics Project^36^, whereas menopause-related genome-wide association study (GWAS) data were obtained from the IEU OpenGWAS project^37^ and published GWAS datasets.

Tissue-expression profiles for genes encoding menopause-associated circulating proteins were obtained from the Genotype-Tissue Expression (GTEx) project^22^. These data were used to characterize tissue-expression patterns, characterize tissue-expression patterns and provide biological context for proteins identified through predictive modeling, regression analyses and longitudinal analyses across the menopausal transition.

Statistical analyses were performed using R (version 4.5.1; R Foundation for Statistical Computing, Vienna, Austria) and RStudio (version 2025.09.0; Posit PBC, Boston, MA, USA).

### Age-specific disease incidence across menopausal status and sex

Age-specific disease incidence was examined among premenopausal women, postmenopausal women and men using longitudinal disease-history data. For each participant, the observation period extended from birth until death or the end of available observation. For participants without a recorded death, the end of observation was defined by their age in 2026. Disease onset was defined using the recorded age at diagnosis for each condition.

Among women, menopausal status was treated as a time-varying characteristic according to age at menopause. At each year of age, women were classified as premenopausal if the evaluated age preceded menopause and postmenopausal if it occurred at or after menopause. Disease events were assigned to the corresponding menopausal group according to menopausal status at disease onset. Men were analyzed separately as a comparison group.

At each year of age, the age-specific disease occurrence proportion was calculated as the number of participants with a recorded first diagnosis at that age divided by the total number of participants under observation at that age. Individuals with a previous diagnosis of the corresponding disease were retained in the denominator.

Disease incidence trajectories were visualized over predefined age ranges: 30–51 years for premenopausal women, 49–70 years for postmenopausal women and 30–70 years for men. Mean age-specific disease occurrence proportions among premenopausal and postmenopausal women aged 49–51 years were additionally calculated to compare disease occurrence across menopausal status within a narrow chronological age range.

### Disease-associated proteomic signatures across menopausal status and sex

To examine how disease-associated proteomic signatures differed across menopausal status and sex, participants were classified into three groups: premenopausal women (Pre-W), postmenopausal women (Post-W) and men.

Disease cases were defined as participants diagnosed with the corresponding condition before or at blood collection, whereas participants with disease onset after blood collection were excluded from the respective analyses. Among women, cases were classified according to menopausal status at disease onset, irrespective of menopausal status at blood collection. Premenopausal cases were defined as women who developed the disease before or at menopause, whereas postmenopausal cases were those who developed the disease after menopause. Controls had no recorded diagnosis of the corresponding disease and were classified according to menopausal status at blood collection. Men were analyzed as a single group without age stratification.

Within each group, associations between individual circulating proteins and disease status were evaluated using logistic regression, with disease status as the binary outcome and protein abundance as the primary predictor, adjusting for age at blood collection. Regression coefficients (β), standard errors, odds ratios (ORs), 95% confidence intervals (CIs) and nominal *P* values were calculated for each protein. Analyses required at least 20 participants overall, including a minimum of five cases and five controls within each group. Multiple-testing correction was performed separately within each group using the Benjamini–Hochberg false discovery rate (FDR) procedure, with FDR < 0.05 considered statistically significant.

Shared and group-specific disease-associated proteins were identified by comparing proteins meeting the FDR significance threshold across the three groups. Overlap was visualized using Venn diagrams, with intersection counts and percentages calculated relative to the total number of unique significant proteins identified for each disease.

For selected diseases, including type 2 diabetes and rheumatoid arthritis, protein–disease associations were further examined using heatmaps of age-adjusted logistic regression ORs across premenopausal women, postmenopausal women and men. Proteins were prioritized according to statistical significance in premenopausal women after FDR correction. Heatmap color intensity represented OR magnitude, and asterisks indicated nominal statistical significance (*P* < 0.05, *P* < 0.01 and *P* < 0.001).

### Age-stratified comparison of disease-associated molecular signatures

To distinguish molecular differences associated with menopausal status from those attributable to age, we performed an additional analysis stratifying men into younger and older groups. Participants were classified into four groups: premenopausal women, postmenopausal women, younger men (≤50 years), and older men (>50 years).

Among men, younger cases were participants aged ≤50 years at blood collection who had developed the disease before or at blood collection. Older cases were participants aged >50 years at blood collection whose disease onset occurred after age 50 but before or at blood collection. Men diagnosed at or before age 50 but sampled after age 50 were excluded. Male controls had no recorded diagnosis of the corresponding disease and were stratified by age at blood collection (≤50 or >50 years).

Within each of the four groups, associations between individual circulating proteins and disease status were evaluated using age-adjusted logistic regression, with disease status as the dependent variable and protein level as the primary predictor. Effect estimates were reported as regression coefficients (β), ORs, and 95% CIs. Statistical significance was determined using Benjamini–Hochberg correction at FDR < 0.05.

Overlap among significant disease-associated proteins across the four groups was assessed using Venn and UpSet analyses. Similarity between premenopausal women and younger men and between postmenopausal women and older men was quantified using the Jaccard index, defined as the number of shared significant proteins divided by the total number of unique significant proteins identified in either group. For proteins significantly associated with disease in all four groups, association patterns were visualized using heatmaps of age-adjusted logistic regression β coefficients. A complementary heatmap displayed mean normalized protein levels among disease cases in each group. Proteins were clustered according to their β-coefficient profiles, and the resulting row order was retained in the protein-abundance heatmap to facilitate direct comparison across groups.

### Longitudinal proteomic and metabolomic remodeling across the menopausal transition

To characterize within-individual molecular changes across the menopausal transition, we analyzed paired proteomic and metabolomic measurements obtained from women before and after the menopause. Analyses were restricted to molecular features measured at both time points.

For each participant and molecular feature, longitudinal change was calculated as the postmenopausal value minus the premenopausal value. One-sample *t*-tests were used to determine whether mean within-individual changes differed from zero. Proteins and metabolites were classified as increasing or decreasing according to the direction of the mean change. Multiple-testing correction was performed using the Benjamini–Hochberg FDR procedure, with FDR < 0.05 considered statistically significant.

To investigate relationships between longitudinal molecular changes and reproductive timing, linear regression models were fitted separately for each protein and metabolite. Within-individual change was modeled as the dependent variable, with age at menopause and years since menopause included as predictors. Analyses were restricted to participants with complete data for the relevant variables, and Benjamini–Hochberg FDR correction was applied across molecular features.

### Functional enrichment and tissue-expression analyses

To identify biological processes associated with molecular remodeling across menopause, proteins exhibiting significant longitudinal increases or decreases were analyzed separately.

Gene Ontology (GO) Biological Process enrichment analyses^38^ were performed to identify pathways overrepresented among proteins increasing or decreasing across menopause. Ingenuity Pathway Analysis (IPA)^39^ was additionally used to identify enriched canonical pathways and evaluate predicted pathway activation or inhibition.

To characterize the tissue-expression patterns of prioritized proteins, we analyzed publicly available transcriptomic data from the Genotype-Tissue Expression (GTEx) project. For each protein-coding gene corresponding to a prioritized circulating protein, expression within each tissue was summarized as the mean log₂(TPM + 1) across samples. Tissue-expression patterns were compared across organs to identify tissues with relatively high expression and provide biological context for the circulating menopause-associated proteins.

### Longitudinal changes in systemic physiological phenotypes

To investigate physiological remodeling accompanying menopause, longitudinal metabolic, vascular, skeletal and other organ-related phenotypes were analyzed in women with measurements obtained before and after menopause.

For each phenotype, within-individual change was calculated as the postmenopausal value minus the premenopausal value. Distributions of measurements at each assessment and longitudinal change scores were visualized using density plots. Paired *t*-tests were used to assess changes between premenopausal and postmenopausal measurements within individuals.

To identify factors associated with physiological remodeling across menopause, linear regression models were fitted using within-individual change scores as the dependent variable. Predictors included age at baseline assessment, age at menopause, years before menopause at the premenopausal assessment, and years since menopause at the postmenopausal assessment. Predictors were evaluated individually or jointly, as appropriate, to assess their associations with longitudinal physiological changes.

### Machine learning–based prediction of age at menopause

To investigate whether circulating molecular profiles captured inter-individual variation in menopausal timing, we developed three complementary machine-learning approaches integrating clinical characteristics with circulating proteomic or metabolomic measurements: Elastic Net regression, Random Forest and extreme gradient boosting (XGBoost). Clinical predictors included chronological age, body mass index (BMI), number of births, age at menarche and age at first childbirth. Age at menopause was modeled as a continuous outcome.

For Elastic Net regression, the dataset was randomly divided into training and held-out testing sets at an 80:20 ratio. Models were trained using the glmnet framework^40^, with cross-validation within the training set to optimize the mixing parameter (α) and regularization parameter (λ), spanning ridge, lasso and Elastic Net penalties. The optimal model was selected according to cross-validation performance.

Random Forest models were implemented using the ranger algorithm^41^ with 500 trees. The number of variables randomly sampled at each split was set to the square root of the total number of predictors, and feature importance was quantified using impurity-based importance. XGBoost models^42^ used gradient-boosted regression trees with squared-error loss, a learning rate of 0.05, maximum tree depth of 6, subsampling ratio of 0.8, column sampling ratio of 0.6 and 500 boosting rounds. Feature importance was quantified using gain.

To assess model performance and robustness, Random Forest and XGBoost models were evaluated across 50 repeated random 80:20 train–test splits. Performance in held-out test sets was assessed using the coefficient of determination (R²), root mean squared error (RMSE) and mean absolute error (MAE), with results summarized as mean ± standard deviation across repeated splits. For model interpretation, non-zero Elastic Net coefficients, Random Forest impurity-based importance scores and XGBoost gain-based importance scores were extracted and ranked to identify features contributing to age-at-menopause prediction.

### Regression analyses of molecular features associated with menopausal timing

To identify circulating molecular features associated with age at menopause, separate linear regression models were fitted for each protein and metabolite. Age at menopause was modeled as the dependent variable, with individual protein or metabolite levels as the primary predictor. Models were adjusted for chronological age and BMI to account for potential confounding by age and adiposity. Multiple-testing correction was performed using the Benjamini–Hochberg FDR procedure, and associations meeting the predefined FDR threshold were considered statistically significant.

### Integration of elastic net and regression analyses and tissue-expression profiling

To prioritize robust molecular signatures associated with menopausal age, proteins identified by elastic net modeling were integrated with those identified by regression analysis. Proteins with nonzero elastic net coefficients were compared with proteins significantly associated with menopausal age after FDR correction in the regression analyses. Proteins identified by both approaches and showing concordant directions of association, based on the sign of the elastic net coefficient and regression effect estimate, were retained. Positively and negatively associated proteins were subsequently analyzed separately.

Tissue-expression patterns of significant proteins were characterized using the GTEx-based approach described above.

### Mendelian randomization analysis

Two-sample MR analyses were performed using the ieugwasr (version 1.1.0), TwoSampleMR (version 0.6.8,^43^) and MR-PRESSO (version 1.0,^44^) R packages. GWAS summary statistics for 2,923 circulating plasma proteins were obtained from previously published data^36^, and menopause-related GWAS summary statistics were obtained from the IEU OpenGWAS project.

Single-nucleotide polymorphisms (SNPs) associated with each exposure at genome-wide significance (P < 5 × 10⁻⁸) were selected as candidate instrumental variables. SNPs were clumped to minimize linkage disequilibrium using an r² threshold of 0.001 and a 10,000-kb window.

Causal effect estimates were evaluated using five complementary two-sample MR methods: inverse-variance weighting (IVW), MR-Egger regression, weighted median, simple mode and weighted mode. Horizontal pleiotropy and heterogeneity were assessed to evaluate potential violations of instrumental-variable assumptions and variability in estimates across genetic instruments. MR-PRESSO was used to identify potential outlier instruments (NbDistribution = 10,000; P < 0.05), and analyses were repeated after outlier exclusion when applicable.

Effect estimates were reported as ORs or regression coefficients (β), as appropriate, with 95% CIs. Leave-one-out analyses were performed by sequentially excluding individual genetic instruments to assess whether estimates were disproportionately influenced by a single SNP.

## Data and materials availability

The data supporting the findings of this study are available in the main text, Supplementary Information, and publicly accessible databases, as indicated. Individual-level UK Biobank data are available to approved researchers through the UK Biobank application and access procedures. This research was conducted using the UK Biobank Resource under Application Number 151101.

## Data Availability

The data supporting this study's findings are provided in the main text and Supplementary Information or are available through the corresponding data repositories. Individual-level UK Biobank data are available to approved researchers through the UK Biobank application and access procedures (https://www.ukbiobank.ac.uk/). We conducted this research using the UK Biobank Resource under Application Number 151101. We obtained genetic association summary statistics from the UK Biobank Pharma Proteomics Project, the IEU OpenGWAS project, and previously published genome-wide association studies. We obtained tissue-expression data from the Genotype-Tissue Expression (GTEx) project. Access to individual-level UK Biobank data is subject to UK Biobank approval and data access policies.

https://www.ukbiobank.ac.uk/use-our-data/apply-for-access/

https://gtexportal.org/

https://opengwas.io/

https://registry.opendata.aws/ukbppp/

## Acknowledgements

We thank members of the Kapahi Lab at the Buck Institute for helpful discussions.

## Author contributions

Y.X. and P.K. conceived and designed the study. Y.X. and S.V. performed data analyses. M.B. and P.K. secured funding. M.B. and P.K. supervised the study. Y.X. prepared the original manuscript draft. All authors contributed to the interpretation of the findings, reviewed and revised the manuscript, and approved the final version.

## Supplementary information

Supplementary Figures S1–S6 and Supplementary Tables S1–S7.

